# Anti-rotavirus antibody before and after ROTARIX associated with risk of severe rotavirus gastroenteritis in infants

**DOI:** 10.64898/2026.11.30.26369299

**Authors:** Gabrielle Lemire, Caroline Brackett, Sarah Woodyear, Kelly E. Seaton, Sheetal Sawant, Ethan Wilson, Jozelyn V. Pablo, Jasmine M. Robles, Andy A. Teng, Adam D. Shandling, Joshua M. Edgar, Keren Hu, Amit Oberai, Angela Yee, Xiaowu Liang, Bert Huffer, Christina Quigley, Alex Carnacchi, Bich Do, Derrick Goodman, M. Umar Qureshi, David L. Slager, Erica Beatman, Ollivier Hyrien, Stan Cryz, Chris Gast, Joseph J. Campo, Gaurav Kwatra, Sarah L. Caddy, Georgia Tomaras, Andrew Fiore-Gartland

## Abstract

Serum samples obtained from infants pre-and post-immunization with either oral ROTARIX^®^ or an experimental, injectable trivalent P2-VP8 vaccine candidate (TV P2-VP8) in a Phase 3 efficacy trial were evaluated for anti-rotavirus antibody to identify prospective biomarkers associated with risk of severe rotavirus gastroenteritis (SRVGE). Assays assessed binding antibodies, intracellular and extracellular neutralization of rotavirus, antibody-dependent cellular phagocytosis (ADCP), and full proteome antibody specificities. Among ROTARIX recipients, higher post-vaccination anti-rotavirus IgA was associated with reduced risk of SRVGE, while no such association was observed for the TV P2-VP8 group. Additional post-ROTARIX correlates of reduced risk included FcαR engagement and anti-VP6 and anti-VP8 IgG3. At baseline, elevated extracellular neutralization was associated with increased risk of SRVGE in the ROTARIX group. Intracellular neutralization was also associated with increased risk, with infants in the highest tertile having a significantly higher risk of SRVGE than infants in the lowest tertile. These results are consistent with published hypotheses that maternally derived antibody interferes with the ability of ROTARIX to engender a protective immune response. Taken together, this study expands our understanding of anti-rotavirus immunity and helps to inform improvement of rotavirus vaccination strategies.

## Introduction

The introduction of live oral rotavirus vaccines (LORVs) has resulted in a worldwide reduction in infant morbidity and mortality due to severe rotavirus gastroenteritis (SRVGE) (1). However, vaccine efficacy (VE) is significantly reduced in low- and middle-income countries (LMICs) and as a result, SRVGE persists as a leading cause of death in children younger than five years old (2, 3). Several overlapping, non-mutually exclusive theories have been proposed to explain the efficacy gap (4–7). Foremost among these is that passively transferred maternal anti-rotavirus (RV) immunoglobulin G (IgG) antibodies reduce vaccine replication, thereby blunting the immune response. The impact of maternal antibodies on vaccine take is supported by cohort studies (4, 7) and recent mechanistic work in animal models (8), however no single factor has been shown to fully explain the global gaps in efficacy.

Attempts to improve immune responses to existing LORVs, including withholding breastfeeding prior to LORV vaccination to reduce potential interference from breastmilk derived IgA (9–11) have been unsuccessful. In an attempt to circumvent the obstacles faced by LORVs, parenterally administered rotavirus vaccines are being developed. Following promising early phase clinical studies with a monovalent P2-VP8 vaccine candidate (12–14), a trivalent version was developed to expand serotype coverage. The trivalent vaccine candidate was found to be safe and immunogenic and reduced shedding of the ROTARIX vaccine strain in a pseudo-challenge model (14). However, in a Phase 3 trial (CVIA 061, NCT04010448), protection against SRVGE was inferior to ROTARIX (15).

Despite the inferior efficacy of TV P2-VP8, the ROTARIX group provided a unique opportunity to identify potential immunological correlates of risk (CoRs) and correlates of protection (CoPs) against SRVGE, leveraging the serum samples collected from the participating infants pre- and post-vaccination. To be consistent with previous studies (16, 17) we define a CoR to be a biomarker associated with disease risk, which could be measured before or after vaccination and which may or may not be related to a vaccine response. A CoP is defined as a CoR measured after vaccination that explains the level of VE, the decrease in risk associated with vaccination. Importantly, both CoRs and CoPs are strictly statistical associations and may not necessarily be directly related to the mechanisms of protection, but nevertheless, can help to accelerate vaccine development.

Development of new rotavirus vaccines is hampered by the absence of validated CoPs, which limits the ability to predict VE from immunogenicity data and necessitates large trials with disease endpoints for vaccine evaluation. Anti-RV serum IgA levels have been proposed as a non-mechanistic CoP following LORV immunization based on results from trial-level VE analysis (18, 19), and individual-level meta-analyses (20), however the strength of this association varies across settings, and IgA incompletely captures vaccine-associated protection. In this study, we analyzed pre- and post-immunization serum samples from the infants in CVIA 061 immunized with ROTARIX or TV P2-VP8 (15) to identify and quantify the association of antibody biomarkers with individual-level risk of acquiring SRVGE.

## Results

### Serum anti-RV IgA binding antibody measured after ROTARIX immunization correlated with reduced risk of SRVGE

Serum samples were obtained from infants that participated in a Phase 3 double-blind, randomized, trial comparing two oral doses of ROTARIX versus three parenteral doses of the TV P2-VP8 candidate (15). The samples provided by infants diagnosed with SRVGE (cases) and a subset of infants without SRVGE (non-cases) were assessed for anti-RV antibody responses (**Table 1**; **Supplementary Table S1**; see Methods). Among ROTARIX recipients, there was a robust anti-RV lysate (RV 89-12) IgA response after vaccination with non-cases having a median response of 14.15 AU/mL (range 0 - 12,243 AU/mL; **Fig. 1A**). The response was lower among SRVGE cases with a median below the lower limit of quantitation (LLOQ) of the assay (range 0 - 1086 AU/mL). In comparison, the median response for both cases and non-cases in the TV P2-VP8 group was below LLOQ (**Fig. 1B**) as there was no VP6 component in this vaccine, and anti-RV lysate assays predominantly measure VP6-specific antibodies (21). We used Cox proportional hazard (CPH) models to estimate the association of individual immune response biomarkers with risk of SRVGE in each group (see Methods). Elevated levels of serum anti-rotavirus IgA at day 85 were associated with lower risk of SRVGE with a hazard-ratio (HR) of 0.51 (95% CI, 0.29 - 0.89; p = 0.019), indicating a 49% decrease in risk per one-log unit increase in anti-RV IgA ELISA (**Table 2**, **Fig. 1C, Supplementary Table S2**). We also examined anti-RV IgA levels as a categorical variable split at the LLOQ into low and high groups (LLOQ 7.5 AU/mL with units comparable to those established by Cheuvart et al. (18)). Infants with high responses at day 85 had an estimated 2.5-fold lower risk of SRVGE relative to those with low responses (HR_high_ 0.4 (95% CI, 0.16 - 0.99; p = 0.049); **Fig. 1D; Supplementary Table S3**). Post-vaccination anti-RV IgA serum ELISA in the TV P2-VP8 group was not significantly associated with acquiring SRVGE. We also employed a non-parametric modeling framework to identify potential non-linear relationships between biomarkers and risk (see Methods), though the flexibility of the model reduces power and can lead to instability in estimation. The non-parametric model of day 85 anti-RV IgA suggests that there is very low risk for infants with IgA levels >20 AU/mL, consistent with the categorical analysis, however the relationship between the biomarker and SRVGE risk was not statistically significant (p=0.835, **Supplementary Table S2**).

**Figure 1.**
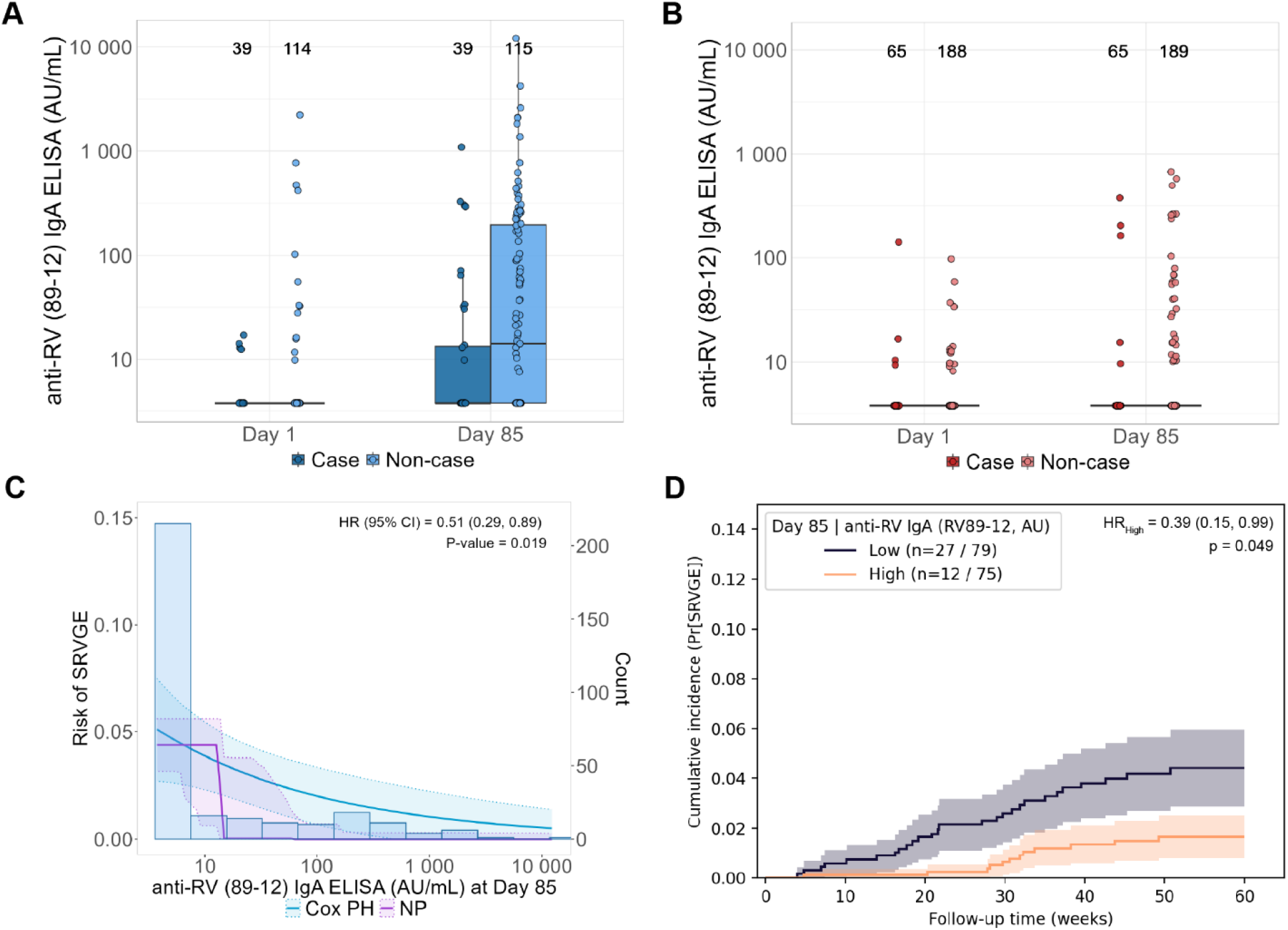
Post-ROTARIX anti-RV IgA associated with reduced risk of SRVGE. (A, B) anti-RV lysate (RV89-12) IgA ELISA magnitude by SRVGE outcome (case vs. non-case), measured before (day 1) and after (day 85) vaccination with ROTARIX (A) or TV P2-VP8 (B). Boxplots indicate the median and interquartile range (IQR) of the superimposed data. Whiskers denote most extreme points ≤1.5 x IQR. Absence of a boxplot implies median and/or IQR at the lower limit of quantitation (LLOQ) (C) Risk of SRVGE by anti-RV (89–12) IgA ELISA for the CPH model (blue, p = 0.018) and non-parametric (NP) model (purple, p = 0.84) with histogram of anti-RV (89–12) IgA distribution overlaid (blue, right y-axis). (D) Cumulative incidence for the ROTARIX group split by Low (n=79) or High (n=75; split at 10 AU/mL) post-vaccination (day 85) anti-RV (89–12) IgA ELISA. Hazard ratio (HR) for High vs. Low infants is provided. The ELISA assay is measured in arbitrary units (AU/mL or AU).

**Table 1.** Characteristics of the immune correlates cohort by treatment group.

|  |  | **Immune correlates sample (phase 2)** |  | **Eligible population from CVIA-061 (phase 1)** |  |
| **Characteristic** | **Statistic** | **ROTARIX (n=154)** | **TV P2-VP8 (n=254)** | **ROTARIX (n=1709)** | **TV P2-VP8 (n=1683)** |
|---|---|---|---|---|---|
| **Sex** |  |  |  |  |  |
| Male | n (%) | 78 (51%) | 130 (51%) | 740 (48%) | 863 (51%) |
| **Country** |  |  |  |  |  |
| Malawi | n (%) | 68 (44%) | 100 (39%) | 527 (34%) | 598 (36%) |
| Zambia | n (%) | 74 (48%) | 130 (51%) | 506 (33%) | 560 (33%) |
| Ghana | n (%) | 12 (8%) | 24 (9%) | 522 (34%) | 525 (31%) |
| **Race** |  |  |  |  |  |
| Black African | n (%) | 154 (100%) | 254 (100%) | 1554 (100%) | 1683 (100%) |
| Asian | n (%) | 0 (0%) | 0 (0%) | 1 (0%) | 0 (0%) |
| Age in days at Sample 1 | Median (Min, Max) | 44.5 (42, 55) | 45 (42, 54) | 44 (42, 55) | 44 (42, 55) |
| **SRVGE P-type** |  |  |  |  |  |
| P[4] | n (%) | 2 (1%) | 3 (1%) | 0 (0%) | 5 (0%) |
| P[6] | n (%) | 12 (8%) | 19 (7%) | 1 (0%) | 21 (1%) |
| P[8] | n (%) | 26 (17%) | 48 (19%) | 5 (0%) | 58 (3%) |
| SRVGE | n (%) | 39 (25%) | 65 (26%) | 6 (0%) | 78 (5%) |
| Week of SRVGE Case | Median (Min, Max) | 29 (4, 50.7) | 22.1 (2.3, 59) | 29 (4, 50.7) | 22.1 (2.3, 59) |

Continuous variables are shown as medians (minimum, maximum) with binary variables expressed as counts. Variables are shown for the eligible population from the parent Phase 3 clinical trial CVIA-061 as well as the sub-sampled, nested case-cohort of infants analyzed for immune correlates of risk. Weeks to SRVGE onset are counted from two weeks post-last vaccination.

**Table 2.**
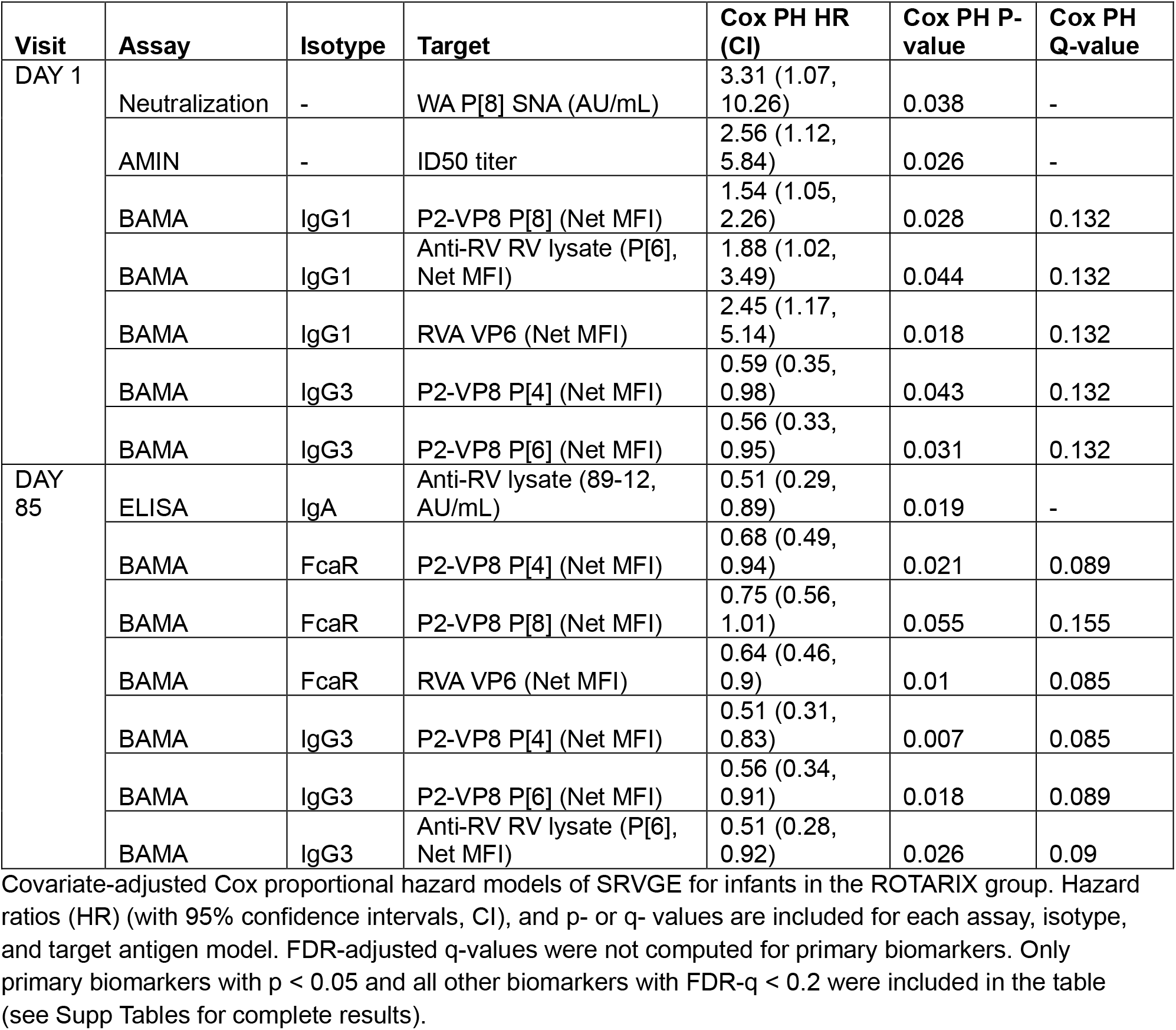
Association of pre-(day 1) and post-vaccination (day 85) biomarkers with SRVGE among ROTARIX group.

| **Visit** | **Assay** | **Isotype** | **Target** | **Cox PH HR (CI)** | **Cox PH P-value** | **Cox PH Q-value** |
|---|---|---|---|---|---|---|
| DAY 1 | Neutralization | - | WA P[8] SNA (AU/mL) | 3.31 (1.07, 10.26) | 0.038 | - |
|  | AMIN | - | ID50 titer | 2.56 (1.12, 5.84) | 0.026 | - |
|  | BAMA | IgG1 | P2-VP8 P[8] (Net MFI) | 1.54 (1.05, 2.26) | 0.028 | 0.132 |
|  | BAMA | IgG1 | Anti-RV RV lysate (P[6], Net MFI) | 1.88 (1.02, 3.49) | 0.044 | 0.132 |
|  | BAMA | IgG1 | RVA VP6 (Net MFI) | 2.45 (1.17, 5.14) | 0.018 | 0.132 |
|  | BAMA | IgG3 | P2-VP8 P[4] (Net MFI) | 0.59 (0.35, 0.98) | 0.043 | 0.132 |
|  | BAMA | IgG3 | P2-VP8 P[6] (Net MFI) | 0.56 (0.33, 0.95) | 0.031 | 0.132 |
| DAY 85 | ELISA | IgA | Anti-RV lysate (89-12, AU/mL) | 0.51 (0.29, 0.89) | 0.019 | - |
|  | BAMA | FcaR | P2-VP8 P[4] (Net MFI) | 0.68 (0.49, 0.94) | 0.021 | 0.089 |
|  | BAMA | FcaR | P2-VP8 P[8] (Net MFI) | 0.75 (0.56, 1.01) | 0.055 | 0.155 |
|  | BAMA | FcaR | RVA VP6 (Net MFI) | 0.64 (0.46, 0.9) | 0.01 | 0.085 |
|  | BAMA | IgG3 | P2-VP8 P[4] (Net MFI) | 0.51 (0.31, 0.83) | 0.007 | 0.085 |
|  | BAMA | IgG3 | P2-VP8 P[6] (Net MFI) | 0.56 (0.34, 0.91) | 0.018 | 0.089 |
|  | BAMA | IgG3 | Anti-RV RV lysate (P[6], Net MFI) | 0.51 (0.28, 0.92) | 0.026 | 0.09 |

Covariate-adjusted Cox proportional hazard models of SRVGE for infants in the ROTARIX group. Hazard ratios (HR) (with 95% confidence intervals, CI), and p- or q- values are included for each assay, isotype, and target antigen model. FDR-adjusted q-values were not computed for primary biomarkers. Only primary biomarkers with p < 0.05 and all other biomarkers with FDR-q < 0.2 were included in the table (see Supp Tables for complete results).

### Day 85 anti-RV IgA, FcαR and IgG3 correlated with anti-RV lysate IgA and shared association with decreased SRVGE risk

To better define the antibody features associated with reduced SRVGE risk, we employed binding antibody multiplex assays (BAMA) assessing antibody isotypes, Fc receptor engagement, and antigen specificities from serum (**Fig. 2, Supplementary Fig. S1**). The magnitude of anti-VP6 FcαR engagement was strongly correlated with the IgA anti-RV lysate ELISA (Kendall tau’s correlation, τ=0.73, p<0.001; **Fig. 2F**) and was significantly associated with reduced risk among ROTARIX recipients (**Fig. 2A**; HR 0.64, 95% CI, 0.46 - 0.9; p = 0.010, FDR-q = 0.085; **Table 2**). Infants with anti-VP6 FcαR engagement levels above the LLOQ had an estimated 3.8-fold lower risk of SRVGE compared to infants with responses below the LLOQ (**Fig. 2E**; 95% CI, 1.39-10; p = 0.009, FDR-q = 0.19; **Supplementary Table S3**). Anti-VP8 FcαR engagement (P[4] and P[8] strains) was also positively correlated with anti-RV lysate IgA (Kendall’s τ_P[4]_=0.49, p _P[4]_ <0.001; τ_P[8]_=0.54, p _P[8]_ <0.001) and shared a similar association with reduced risk of SRVGE (**Fig. 2B**; HR_P[4]_ 0.68 (95% CI, 0.49 - 0.94; p=0.021, FDR-q=0.089); HR_P[8]_ 0.75, (95% CI, 0.56 - 1.01; p=0.055; FDR-q=0.155); **Supplementary Table S3**). Samples from infants that received TV P2-VP8 were not assessed for FcαR engagement using the BAMA assay.

**Figure 2.**
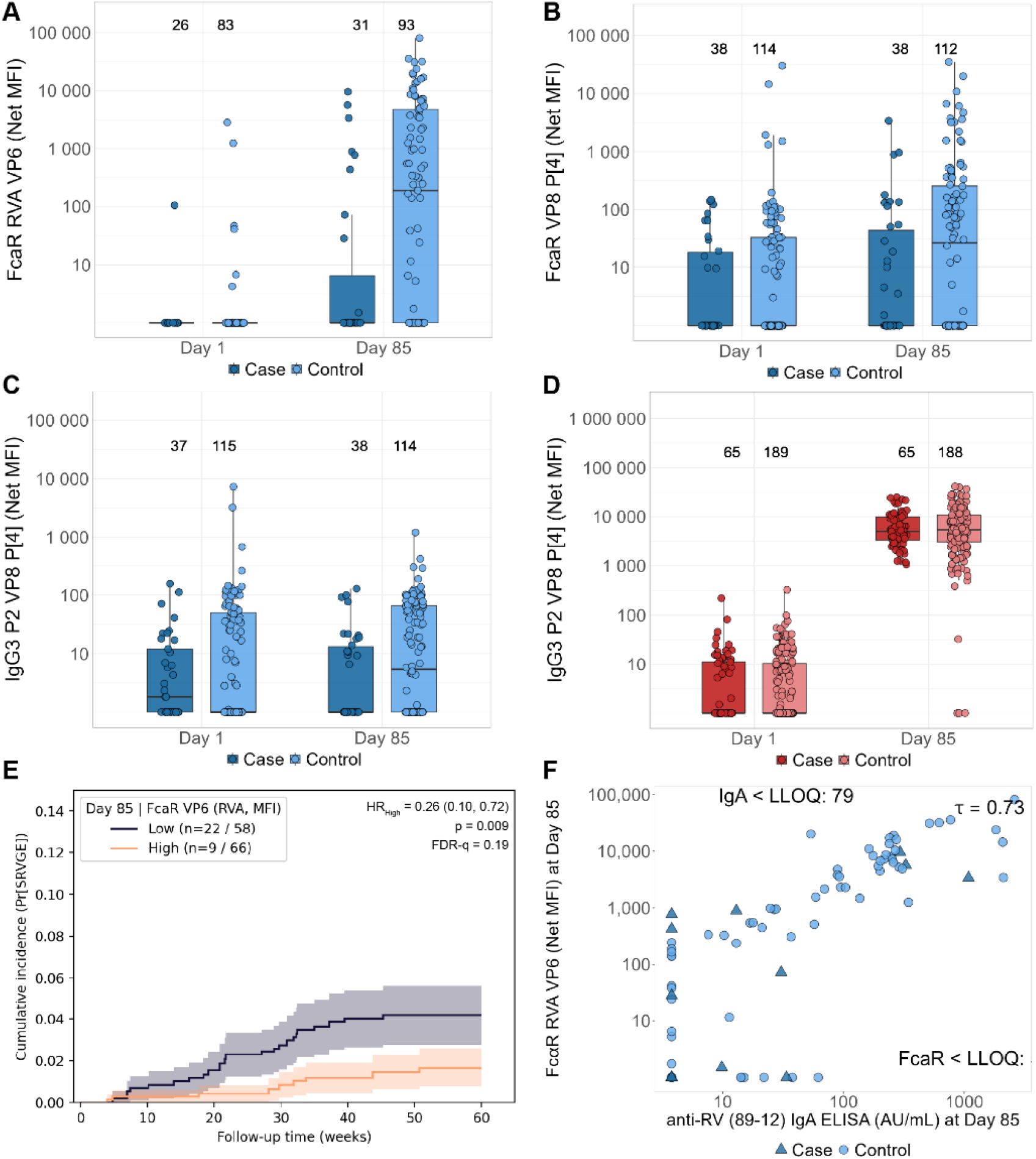
Anti-rotavirus IgG3 antibody and FcαR engagement correlates with SRVGE risk after ROTARIX vaccination. Antibody binding (BAMA) magnitude by SRVGE outcome, before (day 1) and after (day 85) ROTARIX (blue) or TV P2-VP8 (red) vaccination for readouts: (A) FcαR Rotavirus A VP6, (B) FcαR P2-VP8-P[4], (C) IgG3 P2-VP8 P[4], (D) IgG3 P2-VP8 P[4] in the TV P2-VP8 group. Boxplots indicate the median and interquartile range (IQR) of the superimposed data. Whiskers denote most extreme points ≤1.5 x IQR. Absence of a boxplot implies median and/or IQR at the lower limit of quantitation (LLOQ). (E) Cumulative incidence for the ROTARIX group split by Low (n=58) or High (n=66; split at median) post-vaccination (day 85) FcαR Rotavirus A VP6 BAMA. Hazard ratio (HR) for High vs. Low infants is provided. (F) Day 85 anti-RV (89–12) IgA ELISA vs. FcαR Rotavirus A VP6 BAMA, for SRVGE cases (dark blue triangles) and SRVGE non-cases (light blue circles), with annotation of Kendall’s-tau = 0.73 (p-value < .001). BAMA assays are measured in median fluorescent intensity (MFI) units.

Levels of IgG3 binding to VP8 (P[4], P[6] and P[8] P-types) and VP6, as well as IgG1 to VP8, VP6, VP4 and VP7 were also measured (**Fig. 2C, D**). Only anti-VP8 P[4, 6] IgG3 responses were significantly associated with SRVGE risk among ROTARIX recipients at day 85, with significantly lower risk among infants with higher responses (**Fig. 2C**; HR_VP8 P[4]_ 0.51 (95% CI, 0.31 - 0.83; p=0.007, FDR-q=0.085) and HR_VP8 P[6]_ 0.56 (95% CI, 0.34 - 0.91; p=0.018; FDR-q=0.089); **Table 2**). TV P2-VP8 recipients did not show the same significant association. None of the day 85 IgG1 responses were associated with risk of SRVGE including VP8, VP7, VP4 and P[6] RV-lysate among either ROTARIX or TV P2-VP8 recipients, despite all having levels substantially above the LLOQ (**Supplementary Table S2**).

### TV P2-VP8 induced robust IgG1 and IgG3 responses

Though there was no placebo group in this study, the TV P2-VP8 group served as a useful comparator for ROTARIX-induced immune responses. Similar to the ROTARIX group, infants in the TV P2-VP8 group had elevated pre-vaccination levels of anti-RV IgG (**Supplementary Fig. S2**). Though absolute levels of IgG were lower at day 85, after adjusting for previously estimated decay rates of maternally derived antibody (14), it was evident that infants in the TV P2-VP8 group demonstrated robust increases in serum neutralization and anti-P2-VP8 IgG1 and IgG3 binding antibody (P[4], P[6] and P[8]-specific responses; **Supplementary Fig. S3, Supplementary Fig. S2**). Despite robust serum immune responses, the incidence of SRVGE was higher in the TV P2-VP8 group resulting in a relative efficacy (RE) of 43% (95% CI 18–61%) for ROTARIX compared to the TV P2-VP8 group.

### Among infants receiving ROTARIX, baseline serum neutralization of rotavirus was associated with increased risk of SRVGE

Using a serum neutralization assay (SNA), we observed that infants in the ROTARIX group had higher neutralization titers at baseline than after vaccination (**Fig 3A**). Analyses accounting for the half-life of maternal antibody (14), suggested that vaccination with ROTARIX increased serum neutralization by 1.3-fold (median) at day 85 (medians of 1.6-fold among SRVGE positive cases and 1.1-fold among non-cases; **Supplementary Fig. S3**). Infants in the TV P2-VP8 group had similar baseline levels of neutralization with an estimated 4-fold increase at day 85 after accounting for maternal antibody decay (**Fig. 3B**).

**Figure 3.**
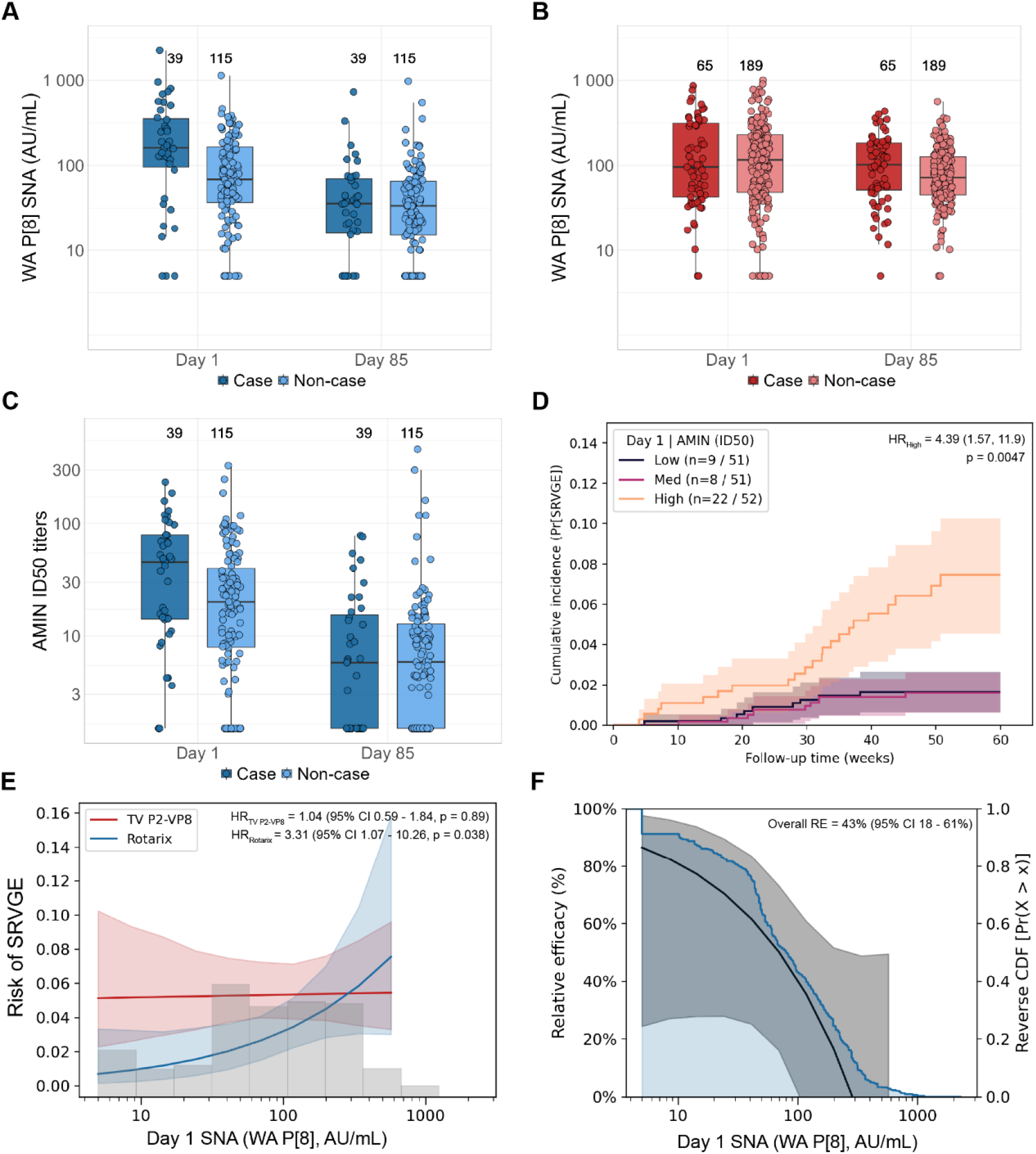
Pre-vaccination extracellular (SNA) and intracellular (AMIN) neutralization correlates with increased risk of SRVGE. Neutralization magnitude by SRVGE outcome, before (day 1) and after (day 85) ROTARIX (blue) or TV P2-VP8 (red) vaccination for (A, B) extracellular serum neutralization (SNA), and (C) antibody mediated intracellular neutralization (AMIN). Boxplots indicate the median and interquartile range (IQR) of the superimposed data. Whiskers denote most extreme points ≤1.5 x IQR. Absence of a boxplot implies median and/or IQR at the lower limit of quantitation (LLOQ). (D) Cumulative incidence for the ROTARIX group split by Low (n=51), Medium (n=51) and High (n=52) tertiles. Hazard ratio (HR) for High vs. Low infants is provided. (E) Risk of SRVGE as a function of day 1 SNA for infants in the ROTARIX (blue) and TV P2-VP8 (red) groups from a CPH model with 95% CI indicated by the shaded area and HR annotated for each group. Histogram of day 1 SNA from both groups is superimposed (gray bars, unitless). (F) Relative efficacy (RE) of ROTARIX versus TV P2-VP8 against SRVGE plotted as a function of day 1 SNA (shaded area indicates 95% CI). Estimated RE is censored at 0%. Overall RE from all study participants was 43%. Reverse cumulative distribution function shows the proportion of infants with SNA > x-axis values (blue, right y-axis).

Although neutralization levels measured at day 85 were not a correlate of SRVGE risk, higher baseline SNA activity was associated with increased risk of SRVGE (HR 3.31, 95% CI, 1.07 - 10.26; p=0.038; **Table 2**; **Supplementary Table S4**), with infants in the top tertile of neutralizing activity having a 3.18-fold higher cumulative risk of SRVGE over the follow-up period (95% CI, 1.18 - 8.52, p = 0.022); **Supplementary Table S5**) relative to the lowest tertile. Unlike the ROTARIX group, SNA activity in the TV P2-VP8 group was not associated with risk of SRVGE at baseline or day 85, as evidenced by similar levels of activity among infants who did and did not develop SRVGE.

Together, the association of SNA with increased risk in the ROTARIX group, combined with the lack of association in the TV P2-VP8 group, prompted further investigation into how the RE of the two regimens was modified by this baseline biomarker. Using a CPH model that included infants from both groups, we found evidence that RE decreased with increasing SNA activity because of the increasing risk of SRVGE in the ROTARIX group as baseline SNA increased (treatment modification of baseline association, p = 0.056; **Fig. 3E, F**). Notably, estimated RE was 80.6% (95% CI, 27.4 - 95.3%) for infants in the 10^th^ percentile of SNA activity, compared to 4.3% (95% CI, −95.9 – 48.8%) for infants in the 90^th^ percentile, suggesting that much of the RE could be explained by, or was modified by, baseline levels of SNA, albeit with the stated statistical uncertainty (95% CIs).

### Higher pre-vaccination antibody-mediated intracellular neutralization (AMIN) activity was associated with increased risk of SRVGE among ROTARIX recipients

To better understand the potential mechanisms underlying the association of day 1, pre-existing immunity with risk of acquiring SRVGE, we also measured the ability of anti-RV antibodies to mediate AMIN. Similar to the extracellular SNA assay, infants had detectable AMIN activity at baseline (median ID_50_ titer 22.6, both groups), which decreased by day 85 (median ID_50_ 4.8, both groups). As with extracellular neutralization, among ROTARIX recipients AMIN activity at day 1 was significantly different between infants who developed SRVGE and those that did not (**Fig. 3C**), with AMIN activity having a positive association with risk (HR 2.56, 95% CI 1.12 – 5.84, p = 0.026; **Table 2**). Categorical modeling of AMIN among ROTARIX recipients showed that the risk of SRVGE was 4.33-fold higher among infants with the highest tertile response at day 1 compared to infants in the lowest tertile (**Fig. 3D**; HR_high_ 4.33, 95% CI, 1.57 – 11.9, p=0.005; **Supplementary Table S5**). The non-parametric modeling analysis was consistent with the CPH models, indicating that both neutralization assays were CoRs among ROTARIX recipients, with a notable increase in risk for infants having a detectable response (>100 AU/mL of SNA and >30 ID_50_ AMIN; non-parametric model, p_SNA_ = 0.012, and p_AMIN_ = 0.01).

### Elevated baseline levels of anti-VP6 and -VP8 IgG1 binding and avidity correlated with neutralization and increased risk of SRVGE in ROTARIX group

Analysis of pre-vaccination antibody responses using BAMA revealed that high IgG1 binding and avidity index (Avidex) were associated with increased risk of SRVGE among ROTARIX recipients. Specifically, anti-VP6 and anti-VP8 IgG1 binding showed the strongest association with increased SRVGE risk, including responses to P2-VP8 P[8] (HR 1.54, 95% CI 1.05-2.26; *p*=0.028, FDR-q=0.132), P6 rotavirus lysate (HR 1.88, 95% CI, 1.02-3.49; p=0.044, FDR-q=0.132), and RVA VP6 (HR 2.45, 95% CI, 1.17-5.14; p=0.018, FDR-q=0.132; **Fig. 4A**, **Fig. 4C**, **Table 2, Supplementary Table S4**). In addition, infants with the highest level of serum IgG1 avidity responses to P2-VP8 P[8] had an estimated 3.1-fold higher risk of SRVGE (HR 3.1, 95% CI, 1 – 9.68; p=0.051, FDR-q=0.42) compared to infants with low levels of IgG1 binding (Low MFI reference group; **Supplementary Table S5, Fig. 4D**). In contrast, high anti-VP8 IgG3 binding responses were associated with decreased SRVGE risk at baseline (HR_P2-VP8 P[4]_ 0.59, 95% CI, 0.35-0.98; p=0.043, FDR-q=0.132; HR_P2-VP8 P[6]_ 0.56, 95% CI, 0.33-0.95; p=0.031, FDR-q=0.132), similar to the association observed at the post-vaccination time point (**Fig. 2C**; **Table 2**).

**Figure 4.**
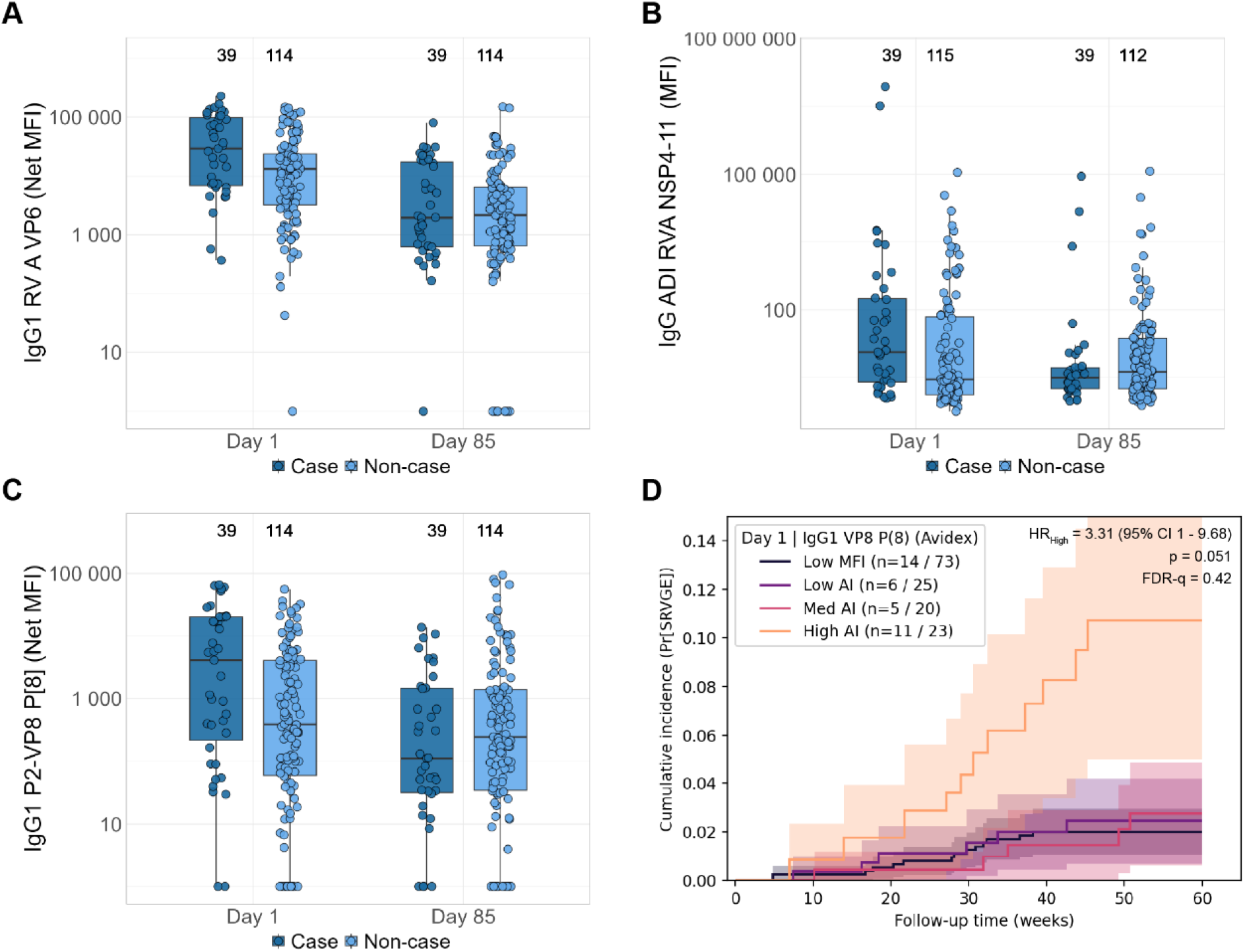
Pre-vaccination (day 1) anti-rotavirus IgG1 antibody correlates with increased SRVGE risk. Antibody binding magnitude by SRVGE outcome, before (day 1) and after (day 85) ROTARIX vaccination for readouts: (A) BAMA IgG1 RVA VP6 Net MFI, (B) ADI IgG RVA NSP4-11 and (C) BAMA IgG1 P2-VP8 P[8] Net MFI. Boxplots indicate the median and interquartile range (IQR) of the superimposed data. Whiskers denote most extreme points ≤1.5 x IQR. Absence of a boxplot implies median and/or IQR at the lower limit of quantitation (LLOQ). (D) Cumulative incidence for the ROTARIX group split by day 1 anti-VP8 P[8] IgG1 Avidex using the categories: Low binding (low median fluorescence intensity, MFI; n=73), Low Avidity Index (Avidex, n=25), Medium Avidity Index (Avidex, n=20) or High Avidity (Avidex, n=23) with Avidex split on the tertiles of the infants with measurable avidity. Hazard ratio (HR) for High AI vs. Low MFI infants is provided.

We also measured antibody-dependent cellular phagocytosis (ADCP) activity in serum samples from day 1 and day 85 in both groups. Though ADCP activity was detected, it was not associated with risk of SRVGE before or after vaccination in either group (**Supplementary Table S2, Supplementary Table S4**).

### Whole-proteome microarrays generated hypotheses about antigenic targets of antibodies before and after vaccination with ROTARIX

To better characterize the antigen specificity of IgG and IgA serum responses before and after vaccination, we designed an antigen array covering the entire rotavirus proteome for two vaccine-matched strains (RVA-WA and RIX4414; Antigen Discovery, Inc.). The array included 35 full-length and segmented proteins (13 RIX4414 strain, 19 Wa strain and 3 NRRV VP8 proteins (P[4], P[6] and P[8]), 340 tiled 25aa and 50aa overlapping fragments, and 13 co-expressed protein combinations (388 total proteins), as well as 0.1µg/mL and 0.03µg/mL NRRV vaccine preparations and 3 concentrations of ROTARIX oral vaccine preparation that were tested for IgG and IgA binding. Antigens were included in the biomarker analysis if more than 10 samples had at least a two-fold increase in signal over background. Generally, serum IgG reactivity was higher than IgA with 59 IgG antigens and 7 IgA antigens selected for analysis (**Fig. 4B**, **Fig. 5**). Among infants receiving ROTARIX, all IgG responses showed a consistent pattern of having higher magnitude at day 1 compared to day 85, consistent with the hypothesis that pre-vaccination responses represent decaying maternal antibodies and are net lower by day 85 even with vaccination. In contrast, the IgA responses increase from low levels at day 1 to higher levels at day 85. Using CPH regression models similar to those applied to other biomarkers in this study, we estimated the association of each isotype-antigen biomarker with risk of SRVGE within the ROTARIX group. At day 1, several IgG responses to RV antigens were significantly associated with an increased risk of SRVGE (FDR-q < 20%), consistent with the positive association of SNA and AMIN at day 1 with SRVGE. For example, anti-NSP4-11 (RVA-Wa) IgG levels were higher among SRVGE cases at day 1 with a HR of 1.35 (95% CI, 1.04 – 1.76; p=0.024, FDR-q=0.108; **Fig. 4B; Supplementary Table S4**); additional antigens had similar associations including whole proteins and tiled fragments from VP8, VP6, NSP4, VP5, VP4, VP7, VP1, NSP5, and NSP3. At day 85, these antigens and all other antigens were not associated significantly with SRVGE. Notably, there was a trend that IgA responses to VP4/VP7, VP8 and VP6 were all negatively associated with SRVGE risk at day 85 (e.g., HR_anti-VP6_ 0.28, 95% CI, 0.08 - 1.04; p=0.058, FDR-q=0.29; **Supplementary Table S2**), consistent with the IgA responses to RV-lysate and FcαR responses at day 85 that were also associated with decreased risk. Among the day 85 IgG antigen binding responses, several also showed a similar “protective” trend including VP1, VP2, VP3, NSP1, NSP2 and NSP4; there was little evidence that these antigens were associated with increased risk at day 1.

**Figure 5.**
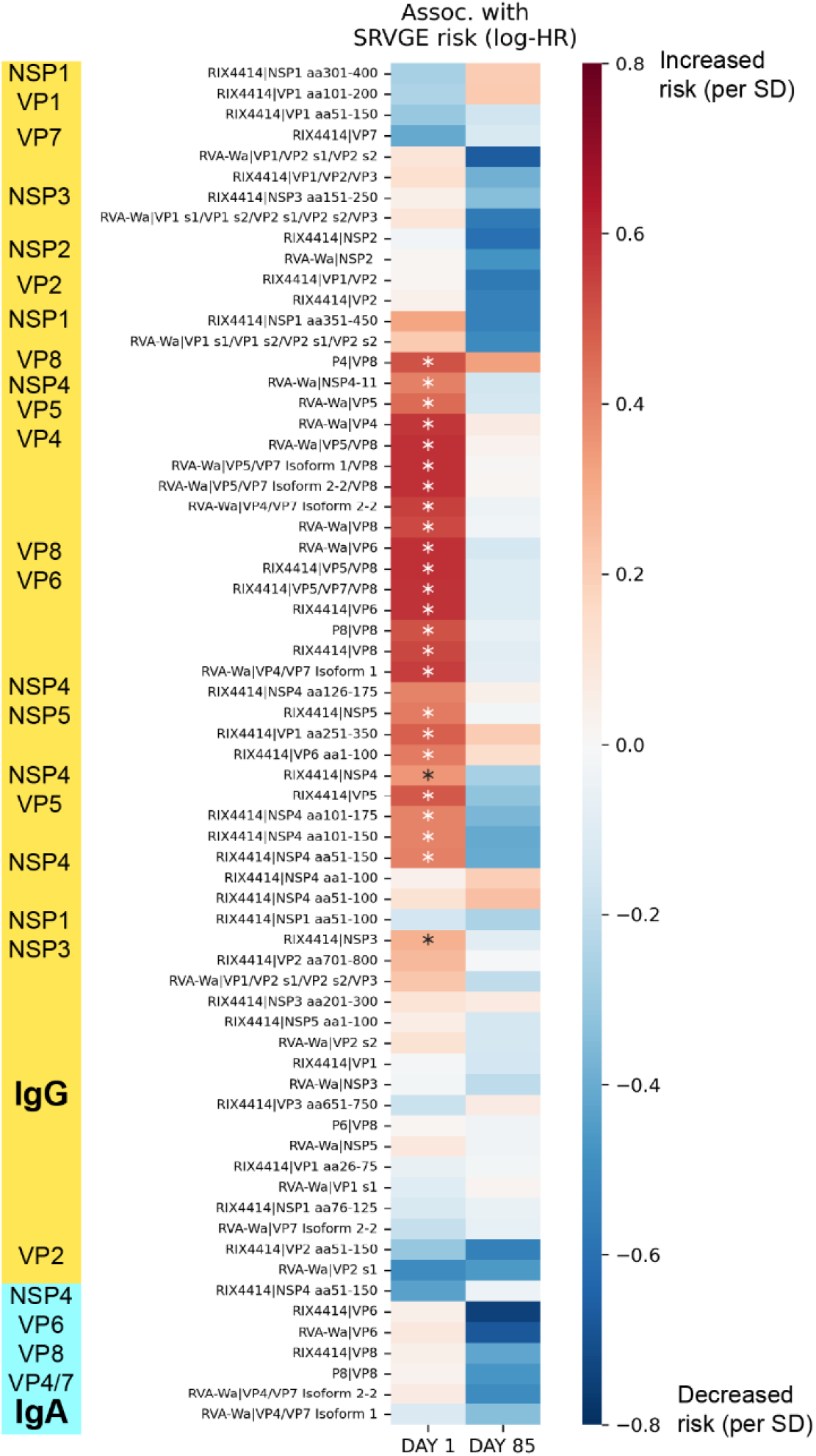
Antigen microarrays for IgG and IgA pre-vaccination (day 1) and post-vaccination (day 85). Whole-proteome microarrays assayed antibody binding to protein antigens from two strains of the rotavirus proteome. Antibody responses are labeled by their isotype (IgG, yellow; IgA, cyan), strain (RVA-Wa or RIX4414) and full-length or fragment region. Isotype-Antigen biomarker combinations included in analysis (59 IgG, 7 IgA) were down-selected from 380 antigens using a criteria of >10 samples with at least 2-fold signal over background. Antigens are clustered by isotype and their association with SRVGE. Select rows are annotated by the viral protein to highlight the diversity of antigens with detectable responses. Association of each biomarker with risk of SRVGE is shown for the pre- (Day 1) and post-vaccination (Day 85) time point (standardized log-hazard ratio; blue/negative=magnitude associated with decreased risk, red/positive=magnitude associated with increased risk). Asterisks denote results that met the FDR-q < 0.20 criteria, adjusted for multiple tests across antigens (Benjamini-Hochberg method).

### Baseline neutralization activity is weakly inversely correlated with ROTARIX-induced IgA

Having observed that pre-vaccination SNA was associated with increased SRVGE risk and post-vaccination anti-RV IgA was associated with reduced risk, we hypothesized that the post-vaccination correlate may be mediated by the pre-vaccination correlate. To investigate this hypothesis, we studied the correlations among day 1 and day 85 immune responses using Kendall’s τ metric which is based on a rank transformation of the data and can appropriately handle data ties at the LLOQ. Among infants in the ROTARIX group, day 85 anti-RV lysate IgA was inversely correlated with day 1 SNA (Kendall’s τ= −0.217, p=2.28e-4; **Fig. 6A**) and day 1 anti-VP8 P[8] IgG1 (τ = −0.268, p<0.001). Despite a significant inverse correlation, substantial variability in day 85 anti-RV IgA responses remained among infants with similar baseline neutralization activity. The variation in IgA could not be fully explained by day 1 neutralization, suggesting that the two biomarkers may both provide partially independent prediction of SRVGE risk.

**Figure 6.**
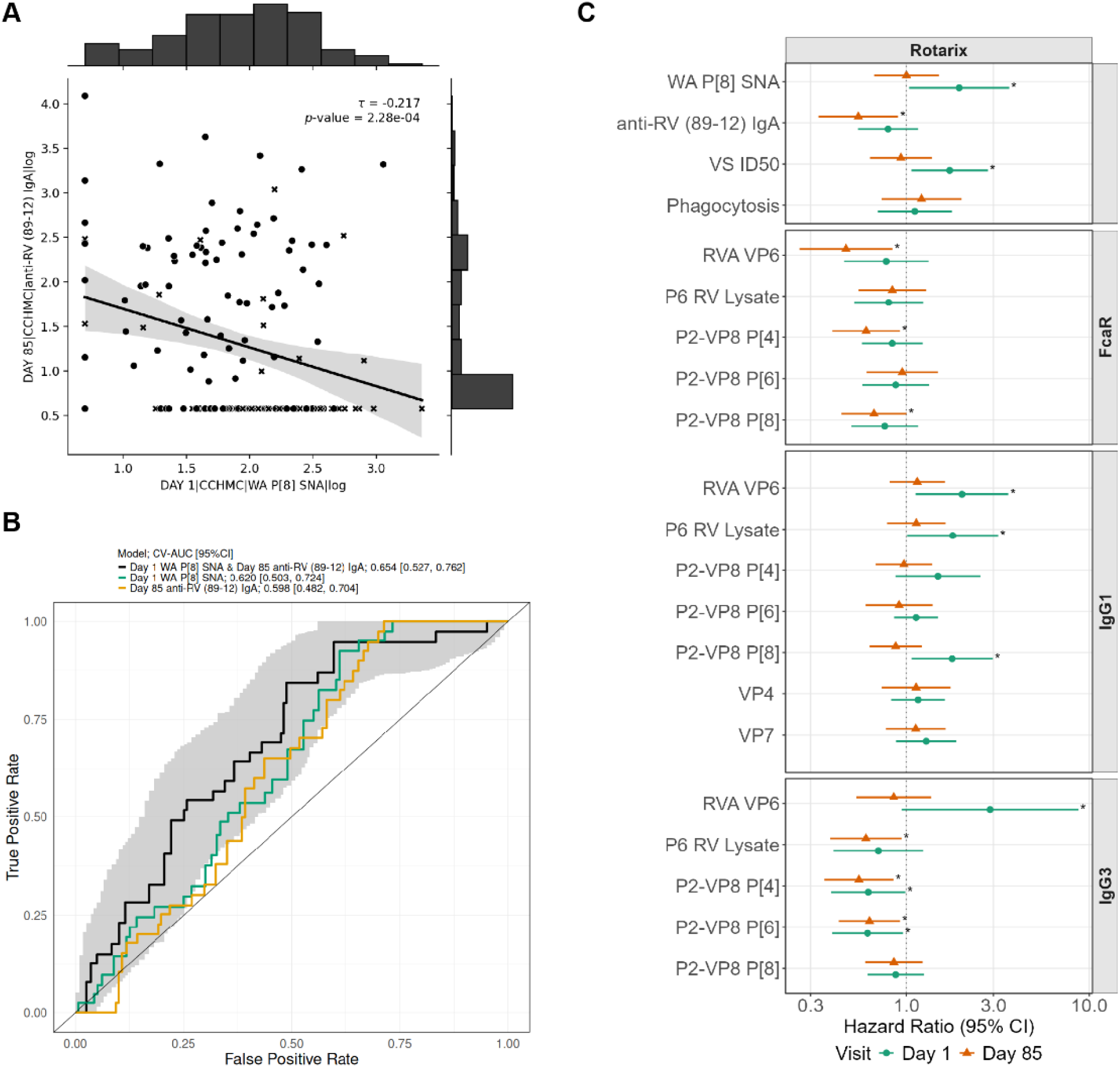
Relation between day 1 and day 85 anti-RV antibody biomarkers among ROTARIX group. (A) Correlation of day 1 serum extracellular neutralization (SNA, WA P[8], AU/mL) versus day 85 anti-RV lysate IgA, annotated with Kendall’s-tau and associated p-value, a non-parametric correlation measure that is robust to ties at the lower censoring limit. Line indicates a linear regression fit with a 95% CI. Histograms on each margin show the distribution of each biomarker. Symbols indicate whether each participant was a SRVGE case (x symbol) or not (non-case, o symbol). (B) Performance of classification of SRVGE case vs. non-case infants demonstrated using a receiver operator curve (ROC) and the cross-validated area under the curve (CV-AUC) for three models: Day 1 SNA + demographics (DM), Day 85 anti-RV IgA + DM and Day 1 SNA + Day 85 anti-RV IgA + DM. For the combined day 1 + day 85 model the shaded area indicates the 95% CI. (C) Forest-plot containing standardized hazard-ratios and 95% CI for ROTARIX CPH models of biomarkers measured pre-vaccination (day 1, green) or post-vaccination (day 85, orange). Asterisks denote p < 0.05 for primary biomarkers or FDR-q < 0.2 for all other markers.

To look more systematically at the ability to predict SRVGE outcome from day 1 and day 85 antibody responses, we conducted a machine learning classification analysis to identify pairs of day 1 and day 85 biomarkers that optimally classify infants who later developed SRVGE (cases) from those that did not (non-cases). An ensemble approach utilizing linear and non-linear models was used to evaluate classification performance of variable pairs; the area under the cross-validated receiver operator curve (CV-AUC) was used to quantify performance with CV-AUC=1 indicating perfect classification of SRVGE cases and CV-AUC=0.5 indicating performance equivalent to random guessing (see Methods). We found that a model based on day 1 SNA and infants’ demographic variables had moderate performance in classification of SRVGE with a CV-AUC of 0.62 (95% CI 0.50 – 0.72; **Fig. 6B**). Similarly, a model based on day 85 anti-RV IgA and demographics had CV-AUC of 0.598 (95% CI 0.482 – 0.704). When the variables were combined, the model with day 1 SNA, day 85 anti-RV IgA and demographics had a CV-AUC of 0.654 (95% CI 0.527 – 0.762). The modest increase in performance, the overlapping bounds of the 95% CI, and their modest correlation do not support a conclusion that the two biomarkers are independent predictors of SRVGE. Additional models with variable pairs from day 1 and day 85 provided qualitatively similar results.

### Sensitivity analyses of strain-specific SRVGE and very severe endpoints were largely consistent with the primary analysis results

We conducted sensitivity analyses in the ROTARIX group using alternative SRVGE endpoints including very severe rotavirus gastroenteritis (VSRVGE) and strain-specific SRVGE (P[6] and P[8]). As there were only two cases of P[4] SRVGE, analyses were not performed for this endpoint. We ran the sensitivity analyses for each of the day 1 and day 85 biomarkers, comparing the results to the primary SRVGE results, with a focus on the biomarkers that were significant predictors of SRVGE (**Fig. 6C**).

Despite reduced statistical power, associations observed for day 85 anti-RV IgA and FcαR engagement, as well as day 1 SNA and AMIN activity, were generally consistent in direction and magnitude with the primary SRVGE analysis (**Supplementary Fig. S4A**). Differences between P[6] and P[8] strain-specific cases were observed in pre- and post-vaccination P[6] RV lysate BAMA measures (day 1 FcaR and IgG3 and day 85 IgG3 and IgG1, FDR-q < 0.2). Boxplots of P[6] RV lysate BAMA split by strain of the SRVGE case showed that much of the variation among P[6] and P[8] SRVGE cases was at low binding levels, with most responses below 100 MFI and all responses below 1000 MFI (**Supplementary Fig. S4B**). Together these results do not suggest that CoR associations with overall SRVGE differed by P-type or disease severity.

## Discussion

We identified both baseline and post-vaccination immune correlates of SRVGE risk among ROTARIX recipients in a clinical trial. Prior to vaccination, elevated levels of extracellular (SNA) and intracellular neutralization (AMIN), as well as IgG1 antibodies, were associated with a significantly increased risk of acquiring SRVGE. In contrast, higher levels of post-vaccination anti-RV IgA, FcαR engagement of VP6, and VP6/VP8-specific IgG3 responses were associated with reduced risk of SRVGE. Together, these findings suggest that lower baseline neutralizing activity was associated with higher vaccine-induced IgA responses and reduced risk of SRVGE following ROTARIX vaccination. Conversely, higher baseline neutralizing activity, attributable to maternal antibody, was associated with lower post-vaccination IgA responses and increased SRVGE risk. The absence of similar associations among TV P2-VP8 recipients further suggests that these relationships may differ for live oral and parenteral rotavirus vaccines. Furthermore, they provide additional insight into the role of specific antigens in rotavirus immunity.

The observation that elevated baseline neutralizing activity was associated with increased risk of SRVGE among ROTARIX recipients, is consistent with a growing body of evidence that maternally derived antibodies can interfere with the immunogenicity and efficacy of LORVs and may explain the reduced efficacy observed in low- and middle-income countries (5, 22). Recent mechanistic work has directly demonstrated that maternal antibody can neutralize LORV strains and blunt vaccine take in animal models (8). Our results extend this literature by linking individual-level, pre-vaccination neutralizing activity to reduced efficacy in humans. Though observed RE of ROTARIX versus TV P2-VP8 was 43% overall, infants with undetectable neutralizing activity had estimated RE greater than 80%, while infants with higher levels of neutralization (90^th^ percentile) had an estimated RE less than 5% (**Fig. 3F**). In the absence of a placebo group, absolute VE cannot be estimated for either ROTARIX or TV P2-VP8. However, these results suggest that heterogeneity in the presence of maternal antibody at the time of vaccination may be an important contributor to variable LORV efficacy globally. Future studies will be important to improve the precision with which we can estimate the relationship between maternal antibody and LORV efficacy at the individual level.

Biologically, the observation of ROTARIX interference is plausible given that transplacental maternal antibody delivered to the infant is exclusively IgG transported across the placenta via the neonatal Fc receptor (FcRn) (23). This transfer favors IgG1 over IgG3, both because IgG1 is the dominant subclass in maternal serum and because IgG1 competes more effectively for FcRn-mediated transport (24, 25), consistent with our observation that day 1 neutralizing activity in this cohort is correlated with levels of anti-RV IgG1. It was also notable that infants having the highest avidity IgG1 seemed to be at highest risk of SRVGE—perhaps 3-fold greater than infants with low avidity or undetectable IgG1 (MFI < 100; **Fig. 4D**)—a reminder that both the quality and quantity of antibody are important in viral (and vaccine) neutralization (26–29). From a previous study in this population, maternal antibodies were estimated to decay with half-lives ranging from 30–40 days (14), making it biologically plausible that at six weeks of age, residual maternal IgG1 could neutralize the live vaccine strain before it can effectively replicate and immunize. Presumably, ROTARIX neutralization must occur within the gut epithelial lining, which raises the inherent limitation of measuring antibody from serum. Antibody can also be transferred from mother to child via breast milk, which has also been proposed as a mechanism for vaccine interference; while infants in this study may have had IgA in the gut via breast milk, the data do not provide insight about these processes.

Though the associations of baseline immunity with SRVGE risk provide biological insight, post-vaccination biomarkers are needed to assess protective immune responses and prioritize novel vaccine candidates. This study provides individual-level evidence that post-LORV serum anti-RV IgA is associated with lower risk of SRVGE, which corroborates previously published meta-analyses identifying IgA as a CoP for LORVs (18, 19). Additional multiplex assays and antigen arrays suggested that FcαR engagement and IgA binding of VP6 and VP8 play an important role in reducing disease risk. Notably, VP6-specific FcαR engagement was highly correlated with the anti-RV lysate IgA ELISA, and showed greater sensitivity, with several infants having undetectable IgA and FcαR binding greater than 100 MFI. Though both IgA and FcαR readouts were statistically significant correlates of SRVGE risk in this study, their performance for the classification of (and prediction of) infants that went on to develop SRVGE was quite limited (CV-AUC of 0.598), consistent with previous studies that have found that IgA seroconversion only partially explains ROTARIX efficacy (18). Combining post-vaccination IgA and pre-vaccination neutralization biomarkers did not substantially improve classification performance, which suggests that the two biomarkers share a signal. However, the overall limited classification performance reinforces that serum biomarkers are fundamentally limited, and that novel assays will be required to measure immune responses that could be used as surrogate endpoints in vaccine development (30, 31). Post-vaccination VP8-specific IgG3 in serum was also associated with reduced risk of SRVGE in the ROTARIX group, however high-levels of the same antibody elicited by TV P2-VP8 were not associated with reduced risk, suggesting that these may be a statistical biomarker of other measured or unmeasured ROTARIX-induced responses, including antibody in the gut. The antigen arrays also generated new hypotheses about potential protective roles of IgG recognizing VP1, VP2, NSP1, NSP2 and NSP4 antigens, with NSP4 being particularly interesting given its role as an enterotoxin and the evidence that anti-NSP4 IgG in acute-phase serum was associated with reduced risk of seizure in infants with RV gastroenteritis (32). Confirmatory clinical trials and mechanistic studies are needed to establish the importance of these specificities in preventing RV infection and disease.

Though the sample size of this study (39 SRVGE cases and 115 non-cases in the ROTARIX group) enabled us to identify significant immune CoR among both baseline and post-vaccination measurements, it is important to reiterate that these are statistical associations, which require mechanistic validation. Antibody measurements from breast milk and from infant stool could help to understand how serum biomarkers relate to antibody in the gut. While antigen arrays and multiplex assays generate hypotheses about important antigen specificities, epitope mapping studies with antibodies isolated from the epithelial lining would be important for validation. Still, this study is a sizable individual-level dataset of infant antibody responses measured before and after ROTARIX vaccination, with paired longitudinal RV disease outcomes. The results generate hypotheses for modifications of LORV regimens to overcome interference from transplacental IgG including higher doses and additional doses in regions where mothers have high exposure to RV. Notably, the results do not generate hypotheses about CoRs for NRRVs, as the ROTARIX CoRs did not translate to the TV P2-VP8 group. Future clinical studies should include baseline collection of serum and/or stool samples for antibody measurements. The post-vaccination results provide hypotheses about the quantity, quality and specificity of antibodies that are required for protection through vaccination including IgA and IgG3 recognition of VP8, VP6 and other RV antigens. With mechanistic validation, these findings may find great use in helping guide antigen selection for the next generation of non-replicating RV vaccines.

## Methods

### Sex as a biological variable

The study cohort included both male and female infants in approximately equal proportions (Table 1). In the cohort overall, male infants had a higher estimated risk of SRVGE (HR 1.54, 95% CI 1.07-2.2; p=0.02). For this reason, all statistical biomarker models included sex as a covariate. Sex modification of biomarker associations were not investigated due to low power.

### Clinical cohort (CVIA 061) and nested case-control cohort sampling design

Serum samples were obtained from infants that participated in a Phase 3 double-blind, randomized, active comparator-controlled trial (ClinicalTrials.gov NCT04010448) (15). The study included two randomized cohorts: one cohort of infants received a parenteral dose of the TV P2-VP8 candidate at 6,10 and 14 weeks of age and an oral placebo at 6 and 10 weeks, while a second cohort received a dose of ROTARIX at 6 and 10 weeks as well as a parenteral placebo at 6, 10 and 14 weeks. Serum samples were obtained at the time of first immunization (study day 1, ∼6 weeks of age) and at 18 weeks, 4 weeks post-TV-P2-VP8-immunization (study day 85) or 8 weeks post-ROTARIX-immunization. A two-phase, nested case-control cohort (NCCC, **Table 1**) drawn from a subset of participants was used for the CoR analysis.

NCCC inclusion criteria included: receiving all vaccine doses per protocol within allowable windows and paired pre- and post-immunization serum samples (day 1 and day 85). All infants with ELISA- and PCR-confirmed, stool-positive rotavirus and a Vesikari score ≥11 were included in the NCCC and referred to as SRVGE cases (or simply cases). SRVGE-positive cases must have occurred after the last serum sample collection. A randomly sampled subset of infants that remained SRVGE-free throughout follow-up (non-cases) were also included in the NCCC, with sampling stratified by age and trial site at a rate of approximately three non-cases to one case. Non-cases had no evidence of RV throughout the study period. Infants with RV-positive mild GE were excluded from the NCCC. Two strata of infants from Ghana who received their first vaccine at day 59 of age or later had no cases of SRVGE; therefore, no non-cases were selected, and these strata were excluded from all analyses. Together, the cases and non-cases make up the immune correlates analysis cohort (**Table 1**).

### Statistics

Primary hypotheses in the ROTARIX arm were pre-specified in a Statistical Analysis Plan (see Statistical Analysis Plan in the Supplementary Materials) with priority for assays with previously published data in the field: anti-RV (89–12) IgA ELISA (AU/mL), Wa P[8] serum neutralization assay (SNA, AU/mL) and the intracellular neutralization assay (AMIN, ID_50_ titer). A multiple hypothesis testing adjustment was not applied to these primary hypotheses. All other immune biomarkers were considered secondary, hypothesis generating tests, and were subjected to a multiplicity adjustment to control the false discovery rate (FDR).

Participants were weighted in regression analyses according to their inverse probability of sampling in the NCCC (inverse probability weighting, IPW; **Supplementary Table S1**), such that analysis results were representative of the entire CVIA 061 study cohort (implemented using the R package *survey* (33)). Time-to-event (time-to-SRVGE) CPH survival models were used with time origin two weeks after the last vaccination and censored at week 60; models were validated with IP-weighted models implemented in the R package *survival* (34) and the Python package *lifelines* (35) with robust variance estimation. CPH models included the covariate sex (female or male) and allowed for varying baseline hazard functions by country (Ghana, Malawi or Zambia). A survival model and a non-parametric model (36) were run for each group (TV P2-VP8 or ROTARIX), sampling day (pre-vaccination, day 1 [6 weeks of age] or post-vaccination, day 85 [18 weeks of age]), and biomarker. The CPH model assumes the biomarker has a log-linear, proportional effect on hazard (i.e., a fixed hazard ratio per unit increase, constant across follow-up), while the non-parametric method makes no assumption about that functional form or the biomarker’s distribution, requiring only that the association be monotonic. Sensitivity analyses were conducted using survival models with alternative disease outcomes defined by the parent trial: very SRVGE (VSRVGE), only P[6]-strain positive SRVGE, and only P[8]-strain positive SRVGE. No models were run on P[4]-strain positive SRVGE cases as there were too few P[4] cases (<2%) (**Table 1**).

To control the FDR, the Benjamini-Hochberg multiplicity adjustment method was applied to non-primary biomarkers and separately to sensitivity analyses, implemented with the R package *stats* (37) to control FDR at 20%.

Continuous biomarkers by visit (day 1 or day 85) and vaccine (ROTARIX or TV P2-VP8) were modeled following a log transformation and an imputation of responses below the lower limit of quantitation (LLOQ) using LLOQ/2. Biomarkers by visit and vaccine were also modeled as categorical variables designating the tertiles of the observed distribution (i.e. low, medium, high; **Supplementary Table S6, S7**).

*SuperLearner* machine learning models were run on pairs of immune variables with demographic variables (38, 39). Parsimonious models of one day 1 and one day 85 variable (with demographics) were assessed to address the targeted question of how pre and post-vaccination biomarkers predict SRVGE; models with additional variables were not considered, to reduce the chance of overfitting. A ten-fold cross-validated area under the curve (CV-AUC) was used to assess model performance. Controlled risk curves and controlled relative efficacy (RE) curves were generated using predicted risk levels for varying biomarker levels while holding covariates constant. Controlled risk curves were generated using survival models and non-parametric models (40) and implemented using the R package *vaccine* (36).

### Laboratory methods

RV-specific antibody responses were measured using several assay platforms including the extracellular serum neutralization assay (SNA), the antibody mediated intracellular neutralization assay (AMIN), IgG and IgA ELISAs, the binding antibody multiplex assay (BAMA) and antigen micro arrays. The laboratory methods and references are detailed in the Supplementary Materials.

### Study approval

This was an ancillary study conducted to extend research from a Phase 3 study evaluating the safety, immunogenicity, and relative efficacy of a novel parenteral rotavirus subunit vaccine (TV P2-VP8) in healthy African infants. The clinical trial was conducted at the Dodowa Health Research Centre, Ghana; Malawi Liverpool Wellcome Research Programme (MLW), Malawi; and the Centre for Infectious Disease Research in Zambia (CIDRZ). The protocol was reviewed and approved by the Institutional Review Board (IRB)/Independent Ethics Committee (IEC) from study sites and the Western Institutional Review Board (IRB Tracking Number: 20190737). All participants were enrolled after written consent was obtained from their parents or legal guardian. The study was carried out in compliance with the Good Clinical Practice (GCP) guidelines, as described in the ICH Harmonized Tripartite Guideline for GCP (E6) 2016, Declaration of Helsinki, concerning medical research in humans (Revised Brazil, 2013) and all local requirements and guidelines.

## Author contributions

GL, CB, and SW contributed equally to data generation, analysis, and writing and share the first author position. CG, JJC, GK, SLC, GT, and AFG contributed equally to project design and writing and share the senior author position.

SC and CG designed and oversaw the clinical trial and provided access to specimens and clinical data. JVP, JMR, AAT, ADS, JME, KH, AO, KES, SS, AC, BD, DG, MUQ, BH, CQ, GK, SLC, GT, and JJC contributed to experimental design, assay and reagent development, and generation and quality control of the antibody and neutralization data. GL, CB, SW, EW, DLS, KH, OH, and AFG performed the statistical analysis. AY, MUQ, and EB provided project coordination and administration. XL, KES, MUQ, JJC, GK, SLC, GT, and AFG provided project oversight.

JJC, GK, SLC, GT, KES, DG, EB, and AFG contributed to data interpretation and wrote or revised the manuscript. AFG, SLC, OH, and GT obtained funding for this study. All authors reviewed and approved the final version of the manuscript.

## AI disclosure

AI was not used in the design of the study, synthesis of results, or drafting of the manuscript. Some analysis code was drafted by AI with human verification.

## Data Availability

All clinical and immune response datasets for these analyses have been released publicly as a figshare archive: 10.6084/m9.figshare.34750701 (reviewer link: https://figshare.com/s/9add16605e735916bccc).

## Acknowledgments

We thank the participants and their families for their participation in the CVIA061 clinical trial. We also acknowledge the contributions of the clinical research site staff. We thank Aaron Deal, Judith Lucas, and Tara McNair for their laboratory support. We thank Bhavesh Borate and Sereyratana Som for their support with data generation and Drienna Holman and Solmaz Shotorbani for their contributions to project administration. We also thank Jessica White and Joanne Csedrik for their assistance in providing the serum samples.

