## Supplemental Materials for "Anti-rotavirus antibody before and after ROTARIX associated with risk of severe rotavirus gastroenteritis in infants"

**Supplemental Laboratory Methods**

Rotavirus Serum Neutralization Antibody (SNA) Assay

Rotavirus-specific antibody responses were measured using immunoassays as previously described (1). Serum neutralizing antibody (SNA) activity was assessed by incubating serial dilutions of heat-inactivated serum with rotavirus prior to infection of MA104 cells, with neutralization titers reported as the effective dilution resulting in a 60% reduction in viral signal (ED40). Rotavirus-specific serum IgA concentrations were measured by indirect ELISA using rotavirus antigen from infected-cell lysate. P2-VP8-specific IgA and IgG antibodies against P[4], P[6], and P[8] antigens were measured by ELISA using recombinant P2-VP8 proteins.

Antibody-mediated intracellular neutralization (AMIN) assay

To evaluate intracellular neutralization, we used an antibody-mediated intracellular neutralization (AMIN) assay. This assay was formatted as an electroporated-antibody-dependent neutralization assay (EDNA), first described for rotaviruses (2) and later adapted for enveloped viruses (3, 4). Three-fold serial dilutions of serum in phosphate buffered saline (PBS) were mixed with 1.2 × 10^5^ MA104 African green monkey kidney cells (American Type Culture Collection, CAT#CRL-2378.1) suspended in Resuspension Buffer R (Neon Transfection System Kit, Thermo Fisher Scientific). All samples were tested in duplicate with each replicate subjected to two separate pulses at 1400 V and a 20 ms pulse width using the Neon Transfection System (Thermo Fisher Scientific). Cells were then incubated for 24 hours in a black-sided 96-well plate (Corning 3340) at 37°C in Dulbecco's Modified Eagle Medium (DMEM, Gibco, CAT#10569-010) supplemented with 10% heat-inactivated fetal bovine serum (Corning, CAT#28622001). Cells were washed once with PBS, then infected for 16 hours with rotavirus (ROTARIX strain) that had been previously activated with 1:100 trypsin in serum-free DMEM. Cells were fixed with methanol:acetone (1:1) for 20 minutes at -20°C. Rotavirus neutralization was quantified by fluorescent focus assay, with cell staining performed using rotavirus polyclonal antibody (sheep, Invitrogen, CAT#PA1-85845) followed by Alexa Fluor 488–conjugated donkey anti-sheep IgG (Invitrogen, CAT#A-11015) and Hoechst 33342 (Invitrogen, CAT#H3570). Stained plates were imaged by a Cytation 7 cell imaging multimode reader (Agilent BioTek) and Gen5 software was used to count fluorescent cells in each well. For a given sample, dilution and replicate, we calculated the response variable, virus-standardized (and blank-subtracted) percent infection, as (mean is at the plate-level):

We used the observed dilutions (*x*) and percent infection relative to virus (*y*) to fit a 4-parameter logistic (4PL) curve for a given sample as:

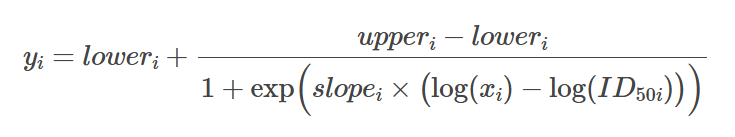

We estimated the ID_50_ based on the predicted dilution at which the sample 4PL curve equals the reference value (e.g. the reference value is 50 percent infection relative to virus), using the virus as the reference. Samples with no activity at the lowest dilution (3) were defined to be below the LLOQ.

Antibody-Dependent Cellular Phagocytosis (ADCP)

The ADCP assay is a qualified assay employing flow cytometric-based technology that measures the ability of antibodies to mediate phagocytosis. Biotinylated antigen conjugated to neutravidin beads are incubated with patient serum or plasma, purified IgG, or monoclonal antibodies. A monocyte cell line (THP-1) is added to the immune complexes and spinoculated at 4°C followed by incubation at 37°C. Cells are then analyzed for bead internalization by flow cytometry (bead positive versus bead negative detection).

Samples were tested in duplicate using the 89-12 whole-virus lysate antigen. The average over the duplicate readouts was calculated and reported as the mean phagocytosis score. A phagocytic score is determined based on the ratio of experimental sample to PBS control. It is defined as:

$$\frac{Participant: percent bead positive cells x MFI bead positive cells}{PBS Control: percent bead positive cells x MFI bead positive cells}$$

The following evaluation criteria were employed for this assay:

1. <30% Coefficient of Variation (CV) between individual replicates within assay, for positive responders.
2. Positive control (pooled human anti-rotavirus reference standard obtained from Caddy Laboratory at Cornell University), negative control (pooled baseline serum from the Vac013 study), and a no antibody control (PBS + beads).
3. Positive responders are defined as having ADCP scores >3.1, with 3.1 being the 95th percentile of negative controls.

Binding antibody multiplex assay (BAMA) and binding avidity

Rotavirus-specific FcαR, IgG1 and IgG3 binding antibody responses were measured on a Bio-Plex (Bio-Rad) instrument (Bio-Plex FM3D) using a standardized custom Luminex based assay (5). Antigen-specific antibody responses were measured at the following dilutions: 1:10 (FcαR), 1:50 (IgG3, Fc gamma R3a), and titrated 1:50, 4-fold, 4 places (IgG1).

Briefly, antigens (VP6, P6 Viral Lysate, P2-VP8-P[4], P2-VP8-P[6], P2-VP8-P[8], VP4, and VP7) were bound to carboxylated fluorescent microspheres (MagPlex, Luminex). Antigen bound microspheres were then incubated with human sera, along with standards and controls, for 30 minutes at 750 RPM and 22°C. Mouse anti-human IgG1 (BioLegend, clone 12G8G11) and Mouse anti-human IgG3 (BioLegend, clone HP6047) followed by Goat Anti-Mouse IgG PE (Biolegend, CAT#405307) were used to detect IgG1 and IgG3 antibody responses. FcαR-PE (FcαR/CD89 from Sino Biological) and Fc gamma R3a (Duke Protein Production Facility) were used to detect FcαR and Fc gamma R3a responses. Assay plates were read on the Bio-Plex FM3D (Bio-Rad) system providing a readout of background subtracted mean fluorescence intensity (MFI).

All samples, controls and standards were assayed in duplicate; negative controls and uncoupled microspheres were included in each assay to ensure binding specificity. Positive and negative controls were included in each assay to ensure assay consistency and reproducibility. Levey-Jennings charts were also utilized to track antigen performance throughout the study.

Antibody avidity reflects the overall binding strength of an antibody to its antigen under denaturing conditions. The BAMA Avidity Index (Avidex) is computed by comparing Net MFI (mean fluorescence intensity minus background) from two parallel assay conditions: a citrate buffer wash (CIT), which disrupts lower-affinity antibody–antigen interactions, and a standard PBS control (6, 7).

The Avidex is calculated as:

$$Avidex Score = 100 x \frac{MFI-Bkgd CIT}{MFI-Bkgd PBS}$$

The Avidex was analyzed as a categorical variable. Samples were first classified based on the PBS Net MFI signal. Samples with Net MFI < 300 were flagged as “Low MFI” due to insufficient signal for reliable avidity index estimation; these samples serve as the reference category. All remaining samples were categorized into three groups — Low Avidex, Medium Avidex, and High Avidex — based on tertile cutpoints of the Avidex computed within each antigen, isotype, visit and treatment combination.

*Antibody profiling using proteome microarrays (ADI antigen arrays)*

Proteome microarrays were fabricated at Antigen Discovery, Inc. (ADI) containing full-length recombinant proteins for VP1, VP2, VP3, VP5, VP6, VP7, VP8, NSP1, NSP2, NSP3, NSP4, NSP5 and NSP6 for Rotavirus strain RIX4414. Overlapping 50 amino acid (aa) and 100 aa fragments (“tiles”) staggered by 25 aa were included for each protein. Additionally, each structural and non-structural Rotavirus A full-length protein from strain Wa was included. Each open reading frame (ORF) sequence PCR-amplified, inserted into the vector pXT7 by recombination in *E. coli* to establish a library of partial or complete coding sequences. Proteins were expressed using a coupled *E. coli* cell-free *in vitro* transcription and translation (IVTT) system (Rapid Translation System, Biotechrabbit, Berlin, Germany, cat. #BR1400201) and spotted onto nitrocellulose-coated glass AVID slides (Grace Bio-Labs Inc., Bend, OR; cat. #GBL305278-20EA) using an Omni Grid Accent robotic microarray printer (Digilabs Inc.; Hopkinton, MA). NRRV vaccine preparations SK NRRV P8 (lot E18R02831), SK NRRV P4 (lot E18R0282) and SK NRRV P6 (lot E18R0283) were spotted at 0.1 and 0.03 µg/mL. ROTARIX oral vaccine preparations were spotted at 1:2 and 1:3 dilution factors and undiluted. Each expressed protein included a 5’ poly-histidine (His) epitope and a 3’ hemagglutinin (HA) epitope. Proteome microarray chip printing and protein expression were quality-checked by probing random slides with anti-His and anti-HA monoclonal antibodies fluorescently labeled and quantifying spot signals using a microarray scanner. Serum samples were probed on antigen arrays at ADI. Samples were pre-incubated with 3mg/mL DH5α *E. coli* lysate for 30 min at room temperature on a rocker and then diluted (1:100) and incubated on the chips overnight at 4°C on a rocker. Bound IgG was detected with DyLight650-conjugated goat anti-human IgG (Bethyl, Fortis Life Sciences, Cat# A80-104D5), and IgA was detected with Cy3-conjugated goat anti-human serum IgA α chain (Jackson ImmunoResearch, Cat# 109-166-011). Washed and dried arrays were scanned, and the spot and background signal intensities (SI) were exported into R package for statistical analysis.

*Additional Statistical Methods*

If a primary continuous biomarker was split into tertiles and at least one category had less than 10% of the participants or at least a third of readouts were below the LLOQ, then the biomarker was analyzed as a binary variable with a split at the LLOQ (Low and High) instead. If two categories within the tertiles had less than 10% of the total cohort, the biomarker, visit and treatment combination were not modeled due to lack of variability (**Supp Table S6**). Continuous BAMA readouts used a lower truncation at 1 (or 0 on the log scale) instead of an LLOQ to determine whether categories were split as tertiles or binary. Continuous BAMA Avidex readouts required a minimum number of valid readouts to compute tertiles and otherwise were not calculated. When calculated those without a valid readout were assigned their own group (Low MFI, no avidity calculate) which resulted in 4 categories per model (Low MFI, Low Avidex, Med Avidex and High Avidex). Continuous exploratory ADI antigen arrays were also split into categories when at least two tertiles had more than 10% of the data. If all three had 10% of the data ADI antigen arrays were analyzed as tertiles, but if one category had less than 10% of the data ADI antigen arrays were analyzed as binary. No readouts were below LLOQ so a cutoff at the median was used when ADI antigen arrays were modeled as binary (**Supp Table S7)**.

**Supplementary Figures**

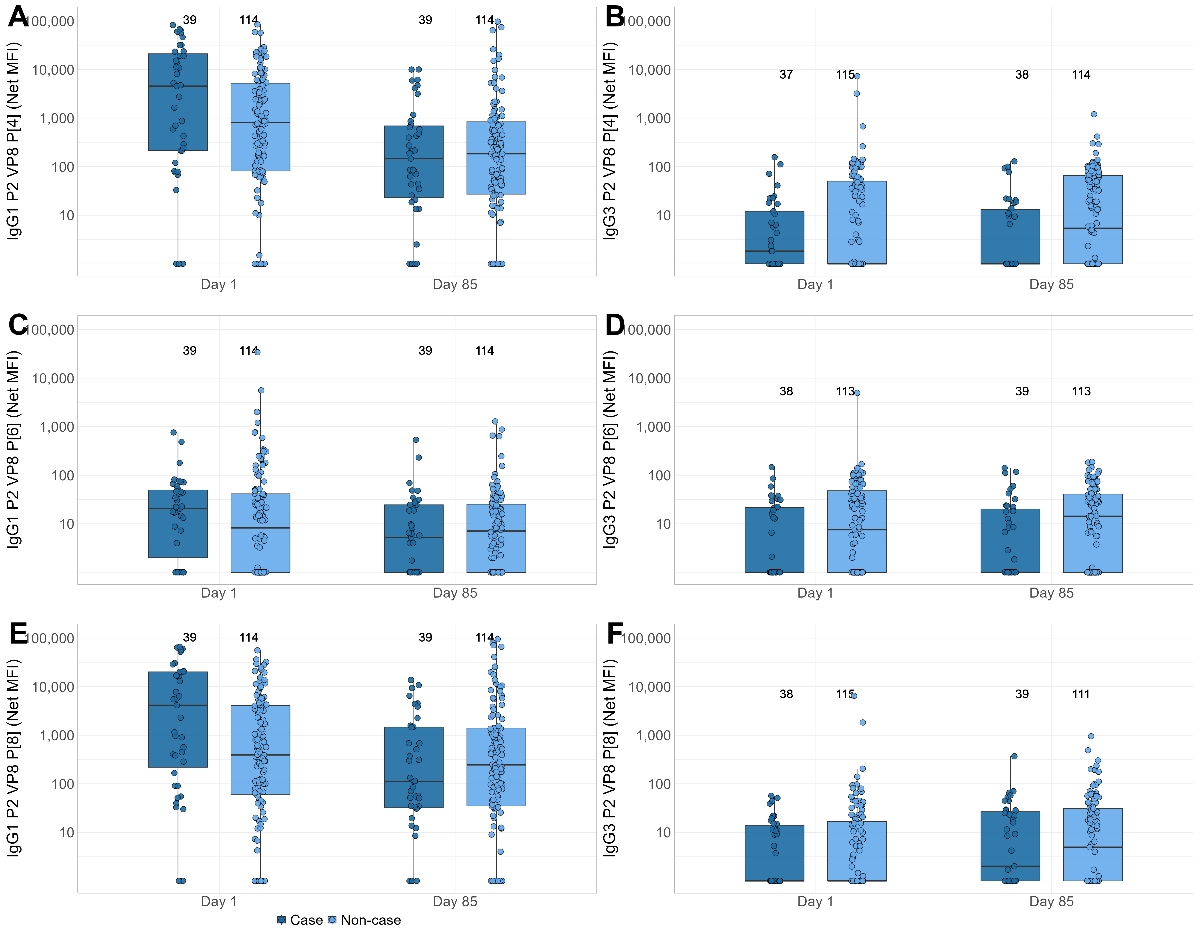

**Supplemental Figure S1. BAMA IgG1 and IgG3 P2 VP8 for P[4], P[6] and P[8] strains share similarities in magnitudes across SRVGE cases and non-cases for infants vaccinated with ROTARIX.** Boxplots are superimposed on the distribution of binding antibodies, with separate boxplots by SRVGE outcome (cases and non-cases). The mid-line of the boxplot denotes the median and ends of the box denote the 25^th^ and 75^th^ percentile. The whiskers denote the most extreme points that were no more than 1.5 times the interquartile range (i.e., height of the box). More IgG1 was detected pre-vaccination and post-vaccination across all three strains of P2 VP8 in comparison to IgG3. The highest IgG1 levels were detected in both SRVGE cases and non-cases in P[4] and P[8] strains (A, D). Median IgG1 levels in SRVGE cases are consistently high than non-cases pre-vaccination (day 1) and then marginally lower post-vaccination.

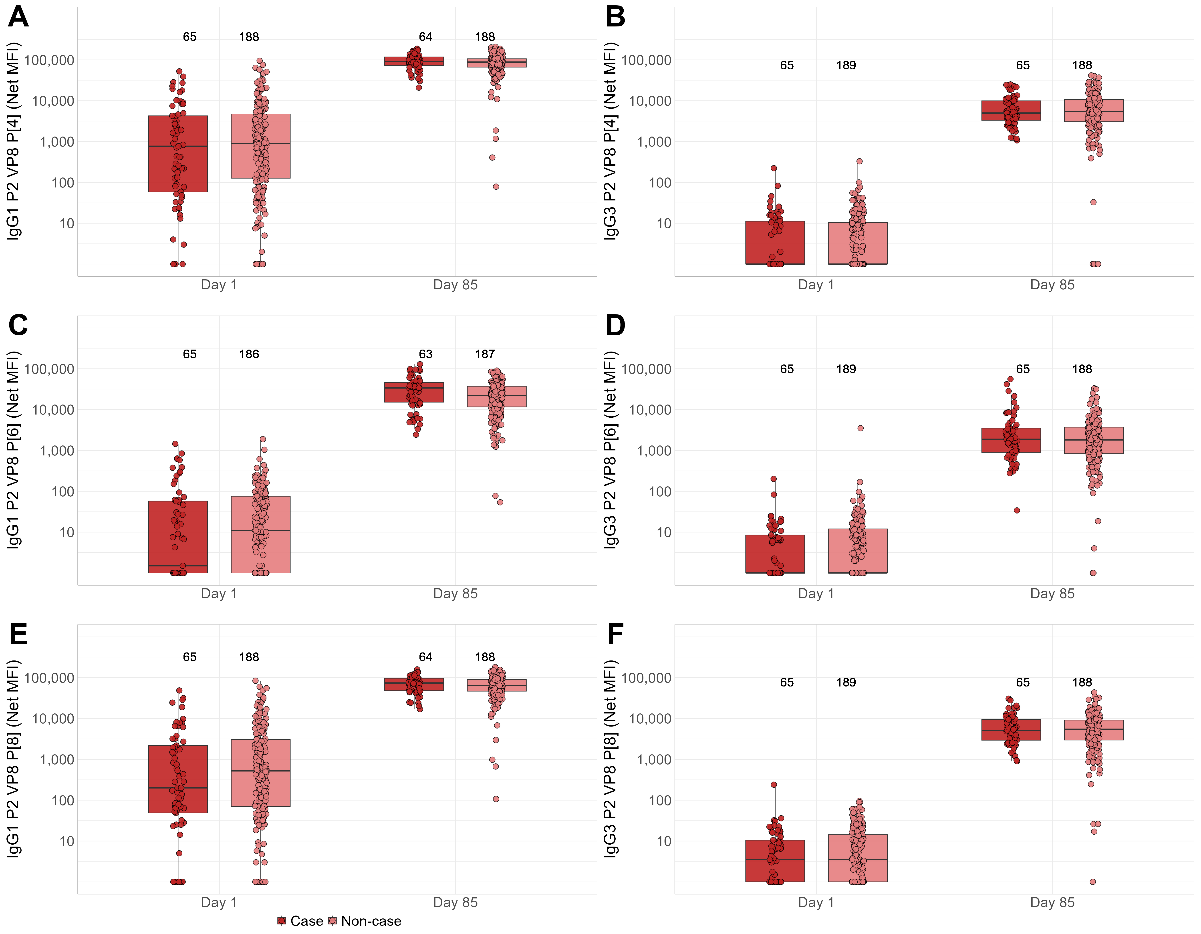

**Supplemental Figure S2. BAMA IgG1 and IgG3 P2 VP8 for P[4], P[6] and P[8] strains are vaccine matched in the TV P2-VP8 arm. Boxplots are lower pre-vaccination across SRVGE cases and non-cases for all three strains and both isotypes in infants vaccinated with TV P2-VP8.** Boxplots are superimposed on the distribution of binding antibodies, with separate boxplots by SRVGE outcome. The mid-line of the boxplot denotes the median and ends of the box denote the 25^th^ and 75^th^ percentile. The whiskers denote the most extreme points that were no more than 1.5 times the interquartile range (i.e., height of the box). More serum IgG1 was measured than serum IgG3 across all three strains of P2 VP8 (A, B, C, D, E, F). The highest IgG1 levels were detected in both SRVGE cases and non-cases in P[4] and P[8] strains (A, D). In contrast to the pattern seen in ROTARIX (LORV) IgG1 and IgG3 (Supp Fig. S1), these vaccine matched TV-P2-VP8 serum readouts drastically increase post-vaccination with little to no differentiation between cases and non-cases.

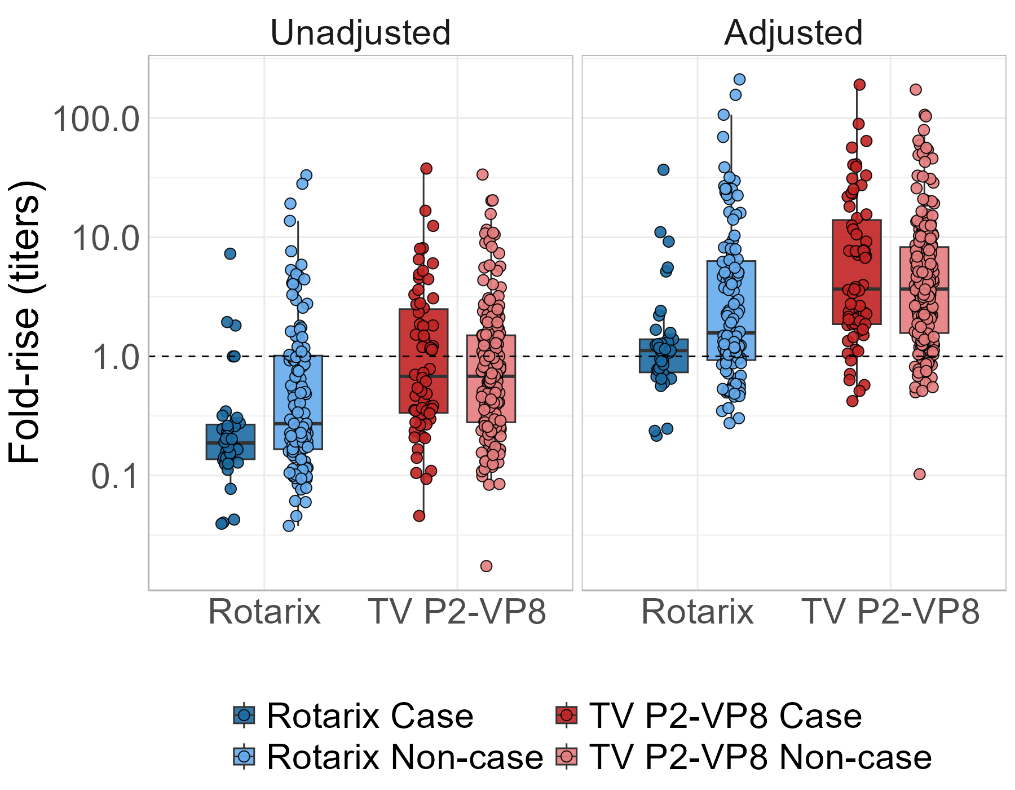

**Supplemental Figure S3. After adjusting for maternal antibody decay SNA neutralization increased for most infants from pre-vaccination (day 1) to post-vaccination (day 85).** Boxplots are superimposed on the distribution of fold-rise of serum antibody neutralization (SNA) titers, with separate boxplots by SRVGE outcome. The mid-line of the boxplot denotes the median and ends of the box denote the 25^th^ and 75^th^ percentile. The whiskers denote the most extreme points that were no more than 1.5 times the interquartile range (i.e., height of the box). Without adjusting for maternal antibody decay (left), many infants’ SNA decreased (i.e. their fold-rise was below 1, denoted by a dashed horizontal line). However, once adjusting for maternal antibodies (right), using a half-life of 35.9 days (8), WA P[8] SNA increased for most infants (i.e. most points are above the dashed line). Fold-rise is defined as titers at actual visit day for the scheduled day 85 timepoint over the actual visit day for the scheduled day 1 timepoint with an adjustment factor using a half-life derived in Groome et. al., 2020 by assay.

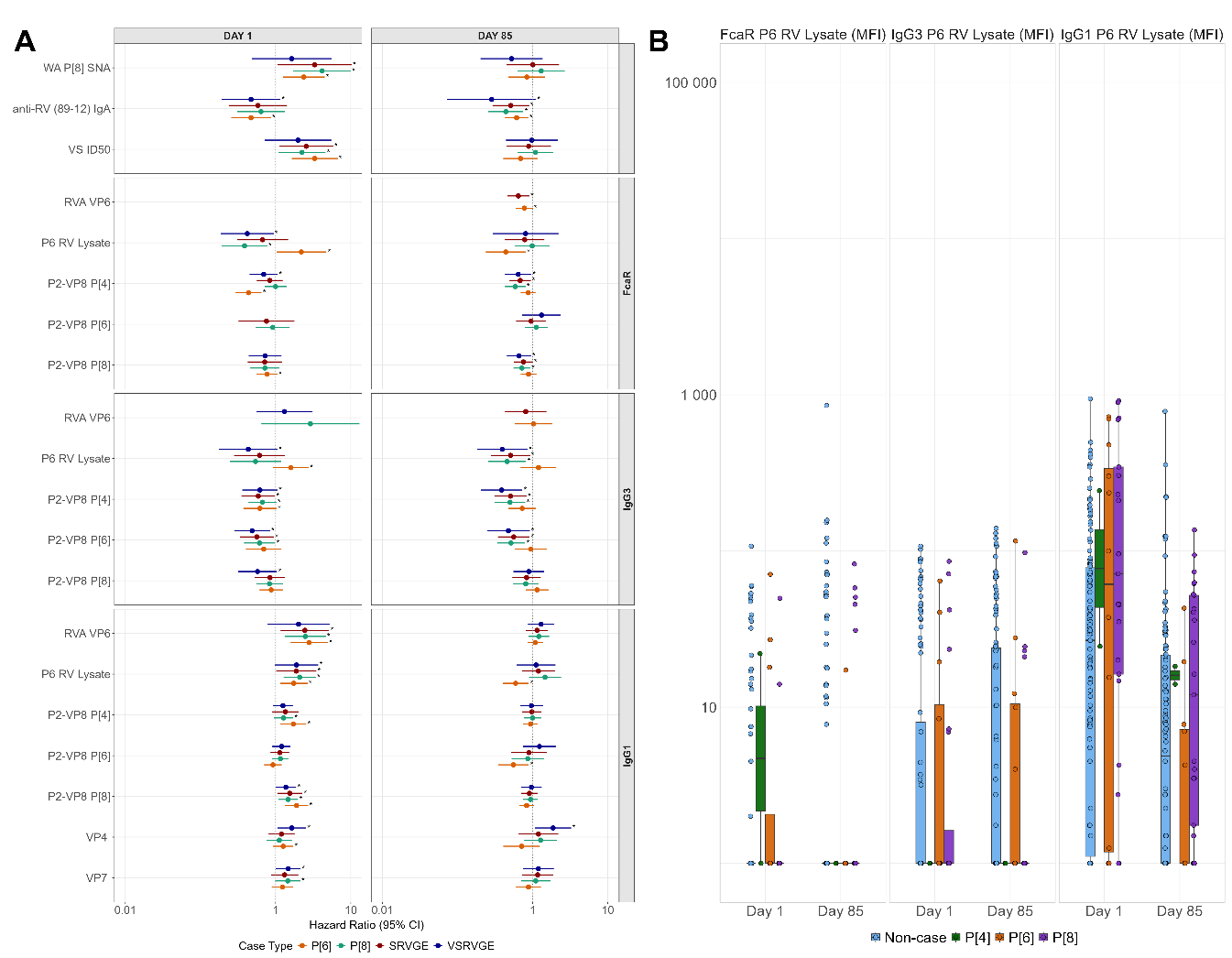

**Supplemental Figure S4. Multiple sensitivity analyses were conducted with alternative endpoints (A) and due to different trends in a few P[6]-specific binding antibody targets FcaR, IgG3 and IgG1 P6 RV lysate binding antibody levels at day 1 and day 85 are shown split by case P-type (B).** The alternative endpoints used in the sensitivity analyses include: very severe rotavirus GE (VSRVGE), only P[6] cases and only P[8] cases. There were too few P[4] cases to run a P[4]-only case analysis. The forest plot shows hazard ratios (HR) with 95% confidence intervals (CI) colored by each of the sensitivity analyses’ alternative endpoints. Results are paneled by pre-vaccination (day 1 on the left) and post-vaccination (day 85 on the right) with primary assays in the top panel and subsequent lower panels split by isotype: FcaR, IgG3 and IgG1. Trends and statistical significance remain largely consistent except for P6 RV lysate (FcaR pre-vaccination, IgG3 pre-vaccination, IgG3 post-vaccination and IgG1 post-vaccination). However, panel B shows how low these readouts were for all P-types and how small the groups are once they are split by P-type.
